# Applying a standardised frailty index construction framework across six African research sites in the AWI-Gen study

**DOI:** 10.64898/2026.12.02.26369397

**Authors:** Kalonji A. Tshisekedi, Luicer Olubayo, Michelle Leal, Nigel J. Crowther, Godfred Agongo, Palwende Romuald Boua, Stephen Tollman, Scott Hazelhurst, F. Xavier Gómez-Olivé, Furahini D. Tluway, Reneilwe Given Mashaba, Hermann Sorgho, Gershim Asiki, Shane A. Norris, Alisha N. Wade, Lisa K. Micklesfield, Michele Ramsay

## Abstract

**Background:** A frailty index measures the proportion of health deficits an individual presents and can be constructed from existing health data. A published ten-step framework developed by Theou and colleagues guides its construction using available health variables. Here, we apply this framework to multisite African cohort data and document decisions on deficit selection, variable coding, and handling of missing data.

**Methods:** We applied Theou and colleagues’ ten-step framework to construct site-specific and harmonised frailty indices using two waves of data from the Africa Wits-INDEPTH partnership for Genomic studies (AWI-Gen), covering six sites in four sub-Saharan African countries. We evaluated the indices against expected frailty characteristics and assessed their associations with all-cause mortality using pooled, site-stratified Cox models.

**Results:** We adapted the framework by raising the missing-data threshold to 10%, lowering the minimum deficit prevalence to 0.5%, and retaining clinically important deficits without positive age associations. Across two assessment waves, site-specific indices contained 25-48 deficits and provided scores for 97.3-98.7% of participants. Spearman correlations with age ranged from 0.17 to 0.39, skewness from 0.24 to 1.13, and 99th centiles from 0.31 to 0.59; women had higher mean scores at five of six sites. Each 0.1-unit increase in baseline frailty was associated with higher all-cause mortality for both site-specific indices (hazard ratio 1.32, 95% confidence interval 1.21-1.43) and the harmonised index (1.27, 1.19-1.35).

**Conclusion:** This worked example provides practical guidance for adapting this ten-step framework to multisite cohort data, supporting frailty measurement despite differences in available variables and missing data.

**Key Points:**

- The ten-step frailty-index framework of Theou and colleagues guided frailty-index construction across six AWI-Gen cohort sites and two data-collection waves.
- Documented adaptations addressed differences in available variables, missing data and deficit prevalence.
- The resulting site-specific and harmonised indices showed expected frailty characteristics and were associated with all-cause mortality.

## Introduction

Frailty describes a state of increased vulnerability to adverse health outcomes associated with the accumulation of health deficits [1,2]. The deficit accumulation approach measures frailty as the proportion of assessed deficits present in an individual, including symptoms, diseases, functional limitations, and clinical or laboratory abnormalities [1,3]. Combining these measures into a continuous frailty index summarises overall health and supports research on frailty and ageing [2,4].

Constructing a frailty index requires decisions about deficit selection, coding, missing data, and evaluation. Although deficits are weighted equally, the contribution of each health domain depends on the variables included [4,5]. The standard procedure of Searle and colleagues established criteria for selecting and coding deficits and examining the characteristics of the resulting index [4]. Subsequent methodological developments and practical experience have informed the expanded ten-step framework of Theou and colleagues, covering variable selection, screening, scoring, and evaluation [5]. The updated guidance provides explicit recommendations for handling missing data, identifying rare or highly correlated deficits, and documenting modifications. It offers a systematic approach to construction and reporting, making decisions explicit and supporting reproducibility and interpretation of indices constructed in different settings [5].

Frailty indices have been used in multicohort studies to examine population differences in frailty, associations with mortality and genetic influences on deficit accumulation [5-7]. However, differences in available variables and missing data may require adaptations to construction recommendations. The Africa Wits-INDEPTH Partnership for Genomic Studies (AWI-Gen) is a longitudinal cohort spanning six sites in four sub-Saharan African countries, with self-reported, clinical and laboratory data. Variation in measurements across sites and assessment periods provides an opportunity to examine how construction decisions affect frailty measurement and cross-site comparisons [8,9].

Here, we apply the ten-step framework across all AWI-Gen sites at two time points. We document adaptations, construct site-specific and harmonised indices, evaluate their characteristics and associations with mortality, and examine how selected construction decisions affect comparisons between sites.

## Methods

### Study population

AWI-Gen is a multicentre population-based cohort established within the Human Heredity and Health in Africa (H3Africa) Consortium. Study design and recruitment have been described previously[9,10]. Wave-1 (2013-2017) assessed 12,032 adults, with recruitment targeting ages 40-60 years, across six sites: Nanoro, Burkina Faso; Navrongo, Ghana; Nairobi, Kenya; and Agincourt, DIMAMO and Soweto, South Africa. Wave-2 (2018-2022) assessed 7,807 participants, including 579 newly recruited at DIMAMO. Informed consent was obtained from all participants at recruitment, and ethical approval was obtained from the University of the Witwatersrand Human Research Ethics Committee (M121029, M16021, M170880 and M2210108), participating institutions and national ethics committees.

### Frailty index construction

We applied the ten-step procedure of Theou and colleagues [5] to construct site-specific frailty indices at each wave: (1) select health-related deficits; (2) exclude variables with >5% missing data; (3) code deficits from 0 (absent) to 1 (fully present); (4) exclude deficits with prevalence <1% or >80%; (5) screen for associations with age; (6) identify highly correlated deficits (r >0.95); (7) confirm that ≥30 deficits spanning several health domains remain; (8) calculate scores as the sum of deficit scores divided by the number assessed, excluding participants missing >20% of items; (9) evaluate index characteristics; and (10) use the index in analyses and report construction decisions. Steps 2-7 were applied separately by site and wave (Figure 1B; Appendix Table 2).

**Figure 1.**
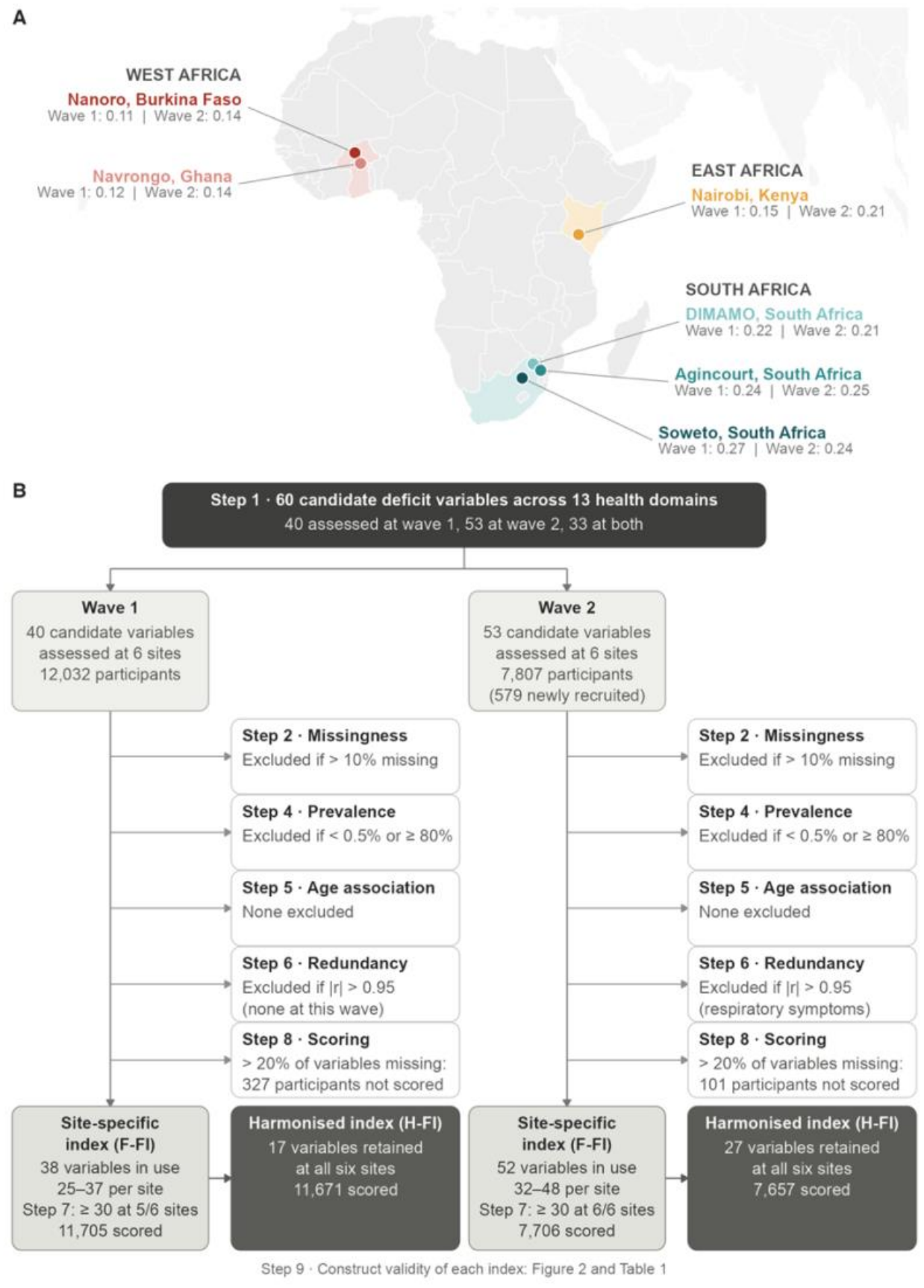
Study sites and variable screening. (A) Six AWI-Gen sites and mean site-specific frailty index scores at each wave. (B) Screening sequence, numbers of candidate variables and participants scored. Step 3 is not shown because recoding removed no variables; Step 7 is summarised in the site-specific index boxes, and Step 9 below the flowchart.

We made four adaptations. First, we excluded sociodemographic characteristics and health behaviours except insufficient physical activity. Second, we raised the missing-data threshold to 10% to retain laboratory and ultrasound measurements. At Soweto, 14 variables were not administered to women; missingness for these variables was assessed among men, and women were scored only on variables administered to them. Third, we lowered the minimum deficit prevalence to 0.5% to retain clinically important conditions at smaller sites. Fourth, we retained clinically established deficits even without positive age associations. Coding rules and screening results are provided in Appendix Tables 1 and 3. Blood pressure was calculated as the mean of the second and third readings; body mass index was calculated using single height and weight measurements.

**Table 1.** Participant characteristics, site-specific frailty index summaries and assessment of four expected frailty index characteristics, by site and wave.

| **Site** | **Wave 1 (2013–2017)** |  |  |  |  |  |  |  |  | **Wave 2 (2018–2022)** |  |  |  |  |  |  |  |  |
|  | **N scored** | **Age, mean (SD)** | **Women, %** | **Items** | **F-FI, mean (SD)** | **ρ age** | **Skewness** | **99th centile** | **Step 9** | **N scored** | **Age, mean (SD)** | **Women, %** | **Items** | **F-FI, mean (SD)** | **ρ age** | **Skewness** | **99th centile** | **Step 9** |
|---|---|---|---|---|---|---|---|---|---|---|---|---|---|---|---|---|---|---|
| Nanoro, Burkina Faso | 2,068 | 49.8 (5.9) | 49.7 | 33 | 0.111 (0.068) | 0.173 | 1.13 | 0.312 | 3/4 | 1,492 | 55.0 (5.8) | 52.5 | 40 | 0.143 (0.069) | 0.197 | 0.85 | 0.350 | 3/4 |
| Navrongo, Ghana | 2,011 | 51.1 (5.8) | 54.2 | 34 | 0.115 (0.075) | 0.213 | 0.98 | 0.353 | 4/4 | 1,180 | 57.0 (5.7) | 57.4 | 32 | 0.136 (0.077) | 0.220 | 0.82 | 0.361 | 4/4 |
| Nairobi, Kenya | 2,002 | 48.8 (5.8) | 54.0 | 37 | 0.151 (0.081) | 0.232 | 0.68 | 0.371 | 4/4 | 1,185 | 54.3 (6.1) | 58.4 | 40 | 0.214 (0.101) | 0.223 | 0.53 | 0.482 | 4/4 |
| DIMAMO, South Africa | 1,393 | 52.1 (8.2) | 69.4 | 36 | 0.219 (0.100) | 0.283 | 0.43 | 0.465 | 4/4 | 1,183 | 58.6 (9.4) | 55.8 | 43 | 0.207 (0.083) | 0.330 | 0.55 | 0.437 | 4/4 |
| Agincourt, South Africa | 2,292 | 58.3 (10.8) | 57.8 | 25 | 0.236 (0.105) | 0.234 | 0.24 | 0.490 | 4/4 | 1,255 | 62.6 (10.5) | 61.1 | 48 | 0.250 (0.083) | 0.387 | 0.33 | 0.461 | 4/4 |
| Soweto, South Africa | 1,939 | 49.2 (5.8) | 47.3 | 33 | 0.270 (0.129) | 0.202 | 0.46 | 0.592 | 4/4 | 1,411 | 55.4 (6.0) | 49.9 | 45 | 0.240 (0.083) | 0.245 | 0.48 | 0.456 | 4/4 |
| **All sites** | **11,705** | **51.7 (8.1)** | **54.8** | **25–37** | **0.182 (0.113)** | — | — | — | — | **7,706** | **57.0 (7.9)** | **55.6** | **32–48** | **0.198 (0.094)** | — | — | — | — |

ρ = Spearman rank correlation with age. Step 9 criteria: (i) positive age association, (ii) right-skewed distribution, (iii) higher mean in women than men, (iv) 99th centile below 0.70. F-FI, site-specific frailty index. Sites are ordered West Africa, East Africa, South Africa. Step 9 was assessed within each site, so it is not shown for all sites combined.

For between-site comparisons, we constructed a harmonised index at each wave using variables that passed screening at all six sites. Wave-1 sensitivity analyses examined the effects of applying the original 5% missing-data threshold, averaging closely related measures into single items, and excluding physical activity (Appendix Table 4).

### Evaluation of the frailty indices

We assessed four expected characteristics: positive Spearman correlation with age, positive skewness, higher mean scores in women, and a 99th centile below 0.70. Sex differences were assessed within sites and across participants, adjusting the latter comparison for age. We compared site rankings by mean site-specific and harmonised scores using Spearman correlation. Harmonised index characteristics are reported in Appendix Table 5.

### Mortality analysis

Deaths were identified during Wave-2 tracing. As exact dates of death were unavailable, deaths were dated to the midpoint between the Wave-1 assessment and the Wave-2 household-visit date at which death was ascertained. Untraced participants were excluded; all deaths were included regardless of cause. Median follow-up was 5.7 years.

Cox models used attained age as the timescale, with delayed entry at Wave-1 assessment and exit at the Wave-2 household-visit date or death. We analysed each baseline index separately, pooling all six sites, stratifying by site and adjusting for sex. Hazard ratios were estimated per 0.1-unit increase in frailty. Additional models were fitted within sites, and discrimination was assessed using Harrell’s C-statistic (Appendix Table 6).

Screening and scoring code are provided in Appendix Syntax. Analyses used R version 4.5.2.

## Results

Site-specific frailty index scores were calculated for 11,705 of 12,032 participants (97.3%) at Wave-1 and 7,706 of 7,807 (98.7%) at Wave-2 (Table 1). Harmonised scores were available for 11,671 (97.0%) in Wave-1 and 7,657 (98.1%) in Wave-2; numbers differed because the participant-level missing-data rule was applied separately to each index (Appendix Table 5). The sections below report the results of each step of the procedure.

### Application of the ten-step procedure

#### Step 1: selecting variables that measure a health problem

We identified 60 candidate deficits across 13 health domains: 40 were available at Wave-1, 53 at Wave-2 and 33 at both waves (Figure 1B; Appendix Table 3). Excluding physical activity reduced the Wave-1 mean harmonised score from 0.212 to 0.202, with little change in site rankings (Spearman correlation 0.94; Appendix Table 4).

#### Step 2: excluding variables with more than 10% missing data

After missing data screening, 38 distinct variables remained available at one or more sites at Wave-1 and 53 at Wave-2. Applying the original 5% threshold would have removed a further 14 variables at one or more sites at Wave-1 and 17 at Wave-2 (Appendix Tables 1 and 3).

Retaining more variables reduced the number of participants with sufficient data for scoring: at Wave-1, 327 participants could not be scored under the 10% threshold, compared with 114 under the 5% threshold. At Wave-2, 101 could not be scored under either threshold. Two variables were retained despite exceeding 10% missingness: low-density lipoprotein cholesterol at Agincourt (11.3%) and HIV status at Nairobi (11.2%; Appendix Tables 1 and 2).

#### Step 3: recoding responses from 0 to 1

Deficits were coded from 0 (absent) to 1 (fully present), with intermediate scores for ordinal responses. Continuous measures were rescaled or classified using clinical or distributional thresholds. Variable-specific coding rules and their justification are provided in Appendix Table 1.

#### Step 4: excluding deficits that are too rare or too common

Using the 0.5% minimum prevalence, self-reported kidney disease, thyroid disorder, cancer, and loss of expression and understanding were excluded as too rare at one or more sites, mainly in West Africa. Deficits exceeding 80% prevalence were self-reported malaria at three sites at Wave-1, lifetime trauma at three sites at Wave-2, and insufficient physical activity at Navrongo at Wave-2 (Appendix Tables 1 and 3).

#### Step 5: screening for association with age

Deficit prevalence generally increased with age. Exceptions included low high-density lipoprotein cholesterol, other lipid measures, and HIV infection, which were retained as clinically important conditions. No variables were excluded at this step (Appendix Table 1).

#### Step 6: screening for correlation between variables

None of the pairwise correlations exceeded 0.95 at Wave-1. At Wave-2, respiratory symptoms and the composite respiratory variable were highly correlated at Agincourt, Nairobi and Nanoro (r = 0.98). We removed the symptom variable at all six sites to avoid overlapping respiratory measures (Appendix Tables 2 and 3).

In sensitivity analyses, averaging related measures, including hypertension and raised systolic and diastolic blood pressure, into single items reduced the wave-1 mean score from 0.182 to 0.153 but left site rankings unchanged (Appendix Table 4).

#### Step 7: counting the variables retained

Site-specific indices contained 25-37 deficits across 9-11 health domains at Wave-1 and 32-48 deficits across 8-13 domains at Wave-2. Only Agincourt at Wave-1 retained fewer than 30 deficits. Its 25-item index was retained because it covered 10 domains and showed all four characteristics assessed in Step 9 (Table 1; Appendix Table 3).

#### Step 8: calculating frailty index scores

Scores were available at both waves for 6,982 participants. Mean site-specific scores ranged from 0.111 to 0.270 at Wave-1 and 0.136 to 0.250 at Wave-2, with the lowest means in West Africa at both waves (Table 1; Figure 1A).

Harmonised indices contained 17 common deficits at Wave-1 and 27 at Wave-2. These produced higher absolute mean scores but preserved the regional ranking observed with the site-specific indices (Appendix Table 5).

#### Step 9: testing the characteristics of the frailty index

All site-specific indices were positively associated with age: Spearman correlations ranged from

0.173 to 0.283 at Wave-1 and 0.197 to 0.387 at Wave-2 (Figure 2A). Distributions were right-skewed, with skewness ranging from 0.24 to 1.13 at Wave-1 and 0.33 to 0.85 at Wave-2 (Figure 2B). All 99th centiles were below 0.70, ranging from 0.312 to 0.592 at Wave-1 and 0.350 to 0.482 at Wave-2 (Figure 2D).

**Figure 2.**
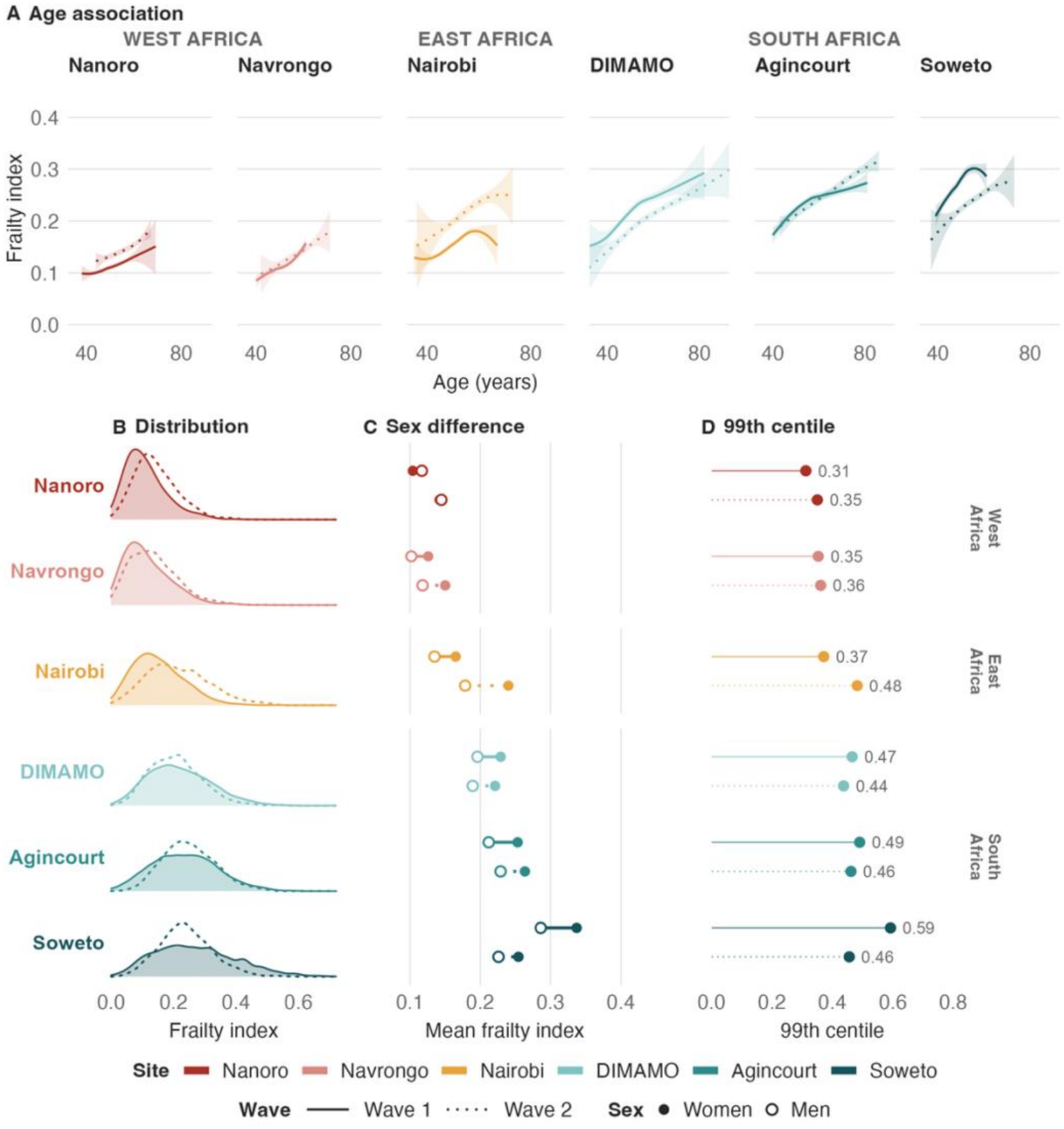
Characteristics of the site-specific frailty indices. (A) Associations with age. (B) Score distributions. (C) Mean scores by sex. (D) The 99th centile of scores, by site and wave.

Women had higher mean frailty-index scores than men at all sites except Nanoro, where men had slightly higher scores at Wave 1 and sex differences were minimal at Wave 2 (Figure 2C). Across all participants, age-adjusted sex differences were 0.041 at Wave 1 and 0.030 at Wave 2 (both p < 0.001). The remaining five sites showed all four expected characteristics at both waves.

#### Step 10: using the frailty index in analyses

Among participants with Wave-1 site-specific scores, 9,575 had known vital status, including 640 who died. Each 0.1-unit increase in baseline frailty was associated with higher all-cause mortality (hazard ratio 1.32, 95% confidence interval 1.21-1.43). The harmonised index showed a similar association (1.27, 1.19-1.35; 9,536 participants, 633 deaths).

Both models pooled all six sites, were stratified by site and adjusted for sex, and used attained age as the timescale. Harrell’s C-statistic was 0.62 for the site-specific index and 0.63 for the harmonised index. Site-specific estimates and discrimination are reported in Appendix Table 6.

## Discussion

We applied the ten-step framework to construct frailty indices across six sites in a sub-Saharan African cohort. The resulting indices largely showed expected frailty characteristics and predicted all-cause mortality, consistent with findings from other population-based cohorts [11–14]. Our study builds on these findings by showing how researchers can apply a common framework to existing health data across sites and assessment waves, despite differences in available measurements.

Decisions made during frailty index construction affect both the health information captured and which participants receive scores. For example, retaining variables with more missing data can preserve health information while leaving fewer participants with enough measurements to calculate a score. Other approaches include imputing missing values after excluding participants with substantial missingness or requiring nearly complete data [11,12,15]. Our sensitivity analyses showed that site rankings were less sensitive to changes in index content than absolute scores. This is consistent with evidence that removing health domains can alter score distributions while having little effect on mortality discrimination [16]

Age associations, sex differences and score distributions provide useful benchmarks, but researchers should interpret them alongside the measurements they include. Women commonly have higher frailty scores despite lower mortality, a pattern known as the male–female health–survival paradox [17]. Most sites showed the expected higher scores among women, whereas one site (Nanoro) showed slightly higher scores among men at Wave-1 and similar scores between sexes at Wave-2. The ten-step framework notes that indices based mainly on performance measures or laboratory tests may show higher frailty scores among men or no sex difference [5,18]. Measurement composition therefore offers one possible explanation for the pattern at Nanoro, which further analyses could explore by examining individual deficits. Although guidance recommends at least 30 deficits, we retained the Wave-1 index at one site (Agincourt) because its 25 deficits covered ten health domains and the index met all four benchmarks. This decision preserved information from that site while recognising that these benchmarks do not replace an assessment of reliability. We therefore highlight the importance of both the number and selection of deficits, and of considering domain coverage alongside deficit counts during frailty index construction [5,19].

The strengths of this study include applying a common framework across six settings, assessing the indices at two waves, and testing how specific construction decisions affected the findings. Missing data and incomplete follow-up may nevertheless have affected our estimates [20]. Differences in the deficits included also require care when comparing scores across sites and waves. In particular, analyses of within-person change should use consistently defined and coded deficits. Overall, this worked example shows how researchers can follow a common framework while adapting to differences in available data. By reporting these decisions and examining their consequences, we offer practical guidance for constructing frailty indices in other multisite cohorts.

## Supporting information

Appendix Syntax

## Data Availability

All data produced in the present work are contained in the manuscript

## Acknowledgements

We thank the AWI-Gen participants for their participation and contribution to this research. We also acknowledge the funders, the H3Africa Consortium, and the study coordinators, field teams and investigators at all six study centres for their sustained contributions throughout the study.

