## Appendix Tables for "Applying a standardised frailty index construction framework across six African research sites in the AWI-Gen study"

**Appendix Table 1.** Data dictionary showing the definition, coding criteria and screening outcome for each candidate deficit variable. Wave indicates whether the variable was assessed at wave 1, wave 2 or both. “Sites retained” gives the number of AWI-Gen sites at which the variable passed screening and entered the site-specific frailty index (F-FI) for wave 1 (W1) and wave (W2) of sample and data collection. “Index” gives the indices that used the variable, the site-specific index (F-FI) and, where it passed screening at all six sites, the harmonised index (H-FI); where this differed between waves, each wave is shown separately. An asterisk (*) marks retention by exception at one site.

| **Domain** | **Variable** | **Wave** | **Definition** | **Coding criteria** | **Sites retained** | **Index** |
| --- | --- | --- | --- | --- | --- | --- |
| **Cardiometabolic** | CVD event | Both | Confirmed cardiovascular disease event history, combines myocardial infarction, angina and stroke. | 1 if angina, myocardial infarction or stroke is confirmed; 0 if all available responses are negative; NA if all three are missing. Source: self-reported event history. | W1: 6/6; W2: 6/6 | F-FI, H-FI |
|  | Carotid IMT, left | Both | Left-side carotid intima-media thickness, an ultrasound marker of subclinical atherosclerosis. | 1 if mean left carotid intima-media thickness ≥0.9 mm; 0 if <0.9 mm; NA if missing [1]. | W1: 5/6; W2: 1/6 | F-FI |
|  | Carotid IMT, right | Both | Right-side carotid intima-media thickness, an ultrasound marker of subclinical atherosclerosis. | 1 if mean right carotid intima-media thickness ≥0.9 mm; 0 if <0.9 mm; NA if missing [1]. | W1: 5/6; W2: 1/6 | F-FI |
|  | Diabetes | Both | Diabetes mellitus, ascertained via self-report, glucose measurement, and/or treatment. | 1 if diabetes is self-reported or treated, fasting glucose is ≥7.0 mmol/L, or random (non-fasting) glucose is ≥11.1 mmol/L; 0 if self-report is negative and no positive criterion applies, or, where self-report is missing, glucose is below the diagnostic threshold; otherwise, NA [2]. | W1: 6/6; W2: 6/6 | F-FI, H-FI |
|  | Diastolic blood pressure | Both | Raised diastolic blood pressure. | 1 if mean diastolic blood pressure (mean of the second and third of three readings) ≥80 mmHg; 0 if <80 mmHg; NA if missing or invalid. Values >130 mmHg were treated as implausible and set to missing [3]. | W1: 6/6; W2: 6/6 | F-FI, H-FI |
|  | Raised fasting glucose | 1 | Raised fasting plasma glucose in participants without diagnosed diabetes. | 1 if fasting glucose ≥6.1 mmol/L; 0 if <6.1 mmol/L; NA if the sample was non-fasting or fasting status was unknown, or if the participant had confirmed diabetes (captured by the diabetes item) [4]. | W1: 3/6 | F-FI |
|  | High cholesterol | 2 | High total serum cholesterol (hypercholesterolaemia). | 1 if self-reported clinician-diagnosed high cholesterol, measured total cholesterol ≥5.0 mmol/L, or current lipid-lowering medication; 0 if self-report is negative and no positive criterion applies, or, where self-report is missing, measured total cholesterol is <5.0 mmol/L; otherwise, NA. | W2: 6/6 | F-FI, H-FI |
|  | Hypertension | Both | Hypertension / raised blood pressure. | 1 if JNC7-classified hypertension (measured BP ≥140/90 mmHg or treatment) is confirmed (primary source); where JNC7 classification is missing, self-reported hypertension is used instead. 0 if JNC7 classification is normotensive, or (where JNC7 is missing) self-report is negative [5,6]. | W1: 6/6; W2: 6/6 | F-FI, H-FI |
|  | Low HDL cholesterol | Both | Low high-density lipoprotein cholesterol (dyslipidaemia). | 1 if HDL cholesterol <1.03 mmol/L (men) or <1.29 mmol/L (women); 0 otherwise; NA if missing [7]. | W1: 6/6; W2: 6/6 | F-FI, H-FI |
|  | Non-HDL cholesterol | Both | High non-HDL cholesterol (total cholesterol minus HDL), a composite atherogenic-lipid marker. | 1 if non-HDL cholesterol (total cholesterol minus HDL cholesterol) ≥3.4 mmol/L; 0 if <3.4 mmol/L; NA if missing. Values <0.5 or >20 mmol/L were set to missing under a study-specific quality-control rule. The 3.4 mmol/L threshold is the moderate-risk non-HDL cholesterol goal [8]. | W1: 6/6; W2: 6/6 | F-FI, H-FI |
|  | Pulse pressure | Both | Wide pulse pressure, a marker of arterial stiffening, particularly in older adults. Related to, but not equivalent to, hypertension status. | 1 if pulse pressure (systolic minus diastolic blood pressure) ≥60 mmHg; 0 if <60 mmHg; NA if either value is missing or invalid. Two records with systolic ≤ diastolic blood pressure had both values set to missing before coding [9]; the ≥60 mmHg threshold is specified for older people and applied here as a prespecified study definition. | W1: 6/6; W2: 6/6 | F-FI, H-FI |
|  | Raised LDL cholesterol | Both | Elevated low-density lipoprotein cholesterol. | 1 if LDL cholesterol ≥3.4 mmol/L (prespecified study threshold); 0 if <3.4 mmol/L; NA if missing or invalid. Zero and negative calculated values were set to missing under a study-specific quality-control rule. | W1: 5/6; W2: 6/6 | W1: F-FI*; W2: F-FI, H-FI |
|  | Resting heart rate | Both | Resting pulse outside the conventional adult range. | 1 if resting pulse <60 or >100 bpm; 0 if 60–100 bpm inclusive; NA if missing. | W1: 6/6; W2: 6/6 | F-FI, H-FI |
|  | Systolic blood pressure | Both | Raised systolic blood pressure. | 1 if mean systolic blood pressure (mean of the second and third of three readings) ≥130 mmHg; 0 if <130 mmHg; NA if missing or invalid [3]. | W1: 6/6; W2: 6/6 | F-FI, H-FI |
|  | Total cholesterol | 1 | Elevated total cholesterol. | 1 if total cholesterol ≥5.2 mmol/L (NCEP borderline-high threshold); 0 otherwise. Values <1.0 mmol/L were treated as implausible and set to missing [7]. | W1: 6/6 | F-FI, H-FI |
|  | Triglycerides | Both | Hypertriglyceridaemia. | 1 if serum triglycerides ≥1.7 mmol/L; 0 otherwise. Values >20 mmol/L were treated as implausible and set to missing [7]. | W1: 6/6; W2: 6/6 | F-FI, H-FI |
| **Renal** | Albuminuria (ACR) | Both | Urinary albumin-to-creatinine ratio, a marker of albuminuria/kidney damage. | 0 = A1 (ACR <3 mg/mmol); 0.5 = A2 (3–30); 1 = A3 (>30) [10]. | W1: 0/6; W2: 3/6 | W1: excluded (steps 2 and 4); W2: F-FI |
|  | Reduced eGFR and/or albuminuria | Both | Reduced eGFR and/or albuminuria at a single assessment, using the KDIGO chronic kidney disease criteria; persistence for ≥3 months could not be confirmed. | 1 if eGFR <60 mL/min/1.73 m² or ACR ≥3 mg/mmol; 0 if no available criterion is met, including when one of the two measurements is missing; NA if both are missing [10]. | W1: 6/6; W2: 6/6 | F-FI, H-FI |
|  | Raised urine protein concentration | Both | Raised urine protein concentration, from a quantitative (not dipstick) urine protein measurement. | 1 if urine protein >0.15 g/L (150 mg/L); 0 if ≤0.15 g/L; NA if missing. | W1: 5/6; W2: 6/6 | W1: F-FI; W2: F-FI, H-FI |
|  | eGFR (kidney function) | Both | Estimated glomerular filtration rate, a marker of kidney function / CKD severity. | 0.00 = G1 normal or high (eGFR ≥90); 0.25 = G2 mildly reduced (60–89); 0.50 = G3a mildly to moderately reduced (45–59); 0.75 = G3b moderately to severely reduced (30–44); 1.00 = G4–G5 severely reduced or kidney failure (<30) [10]. | W1: 6/6; W2: 6/6 | F-FI, H-FI |
| **Body Composition** | Obesity (overweight/obese) | Both | Overweight or obesity status, the upper tail of the U-shaped BMI relationship. | 0.00 = normal weight (BMI 18.5–24.9); 0.50 = overweight (BMI 25–29.9); 1.00 = obese (BMI ≥30). Underweight participants are coded as missing on this item because they are captured by the separate underweight deficit [11]. | W1: 4/6; W2: 3/6 | F-FI |
|  | Subcutaneous fat | 1 | Excess subcutaneous fat depth (ultrasound-measured). | 1 if ultrasound subcutaneous fat depth is at or above the sex-specific, cohort-wide 80th percentile; 0 otherwise. | W1: 5/6 | F-FI |
|  | Underweight | Both | Underweight status, one tail of the U-shaped BMI-mortality/morbidity relationship. | BMI <18.5 kg/m² = 1; all other categories = 0. Coded as a separate item from overweight/obesity because BMI's relationship to risk is U-shaped [11]. | W1: 6/6; W2: 6/6 | F-FI, H-FI |
|  | Visceral fat | Both | Ultrasound-measured visceral (abdominal) fat depth, a marker of central adiposity. | 1 if ultrasound visceral fat depth ≥7.0 cm (men) or ≥6.0 cm (women); 0 otherwise. Thresholds are a prespecified study definition [12]. | W1: 5/6; W2: 1/6 | F-FI |
|  | Waist–hip ratio | Both | Waist-to-hip ratio, a measure of central/abdominal obesity. | 1 if waist–hip ratio ≥0.90 (men) or ≥0.85 (women); 0 otherwise. Values >1.5 were treated as data-entry errors and set to missing; values between 1.0 and 1.5 were retained [13]. | W1: 5/6; W2: 6/6 | W1: F-FI; W2: F-FI, H-FI |
| **Phenotypic Frailty** | Chair-stand time | 2 | Five-times-sit-to-stand test time, a proxy for the Fried slowness and lower-extremity-strength criterion. | Site-stratified (not sex-stratified) 80th percentile of standing time; at or above the threshold (slowest 20%) = 1, else 0. | W2: 5/6 | F-FI |
|  | Gait speed | 2 | Timed walking speed over a short course, the Fried frailty phenotype "slowness" criterion. | Site- and sex-stratified 20th percentile of gait speed from a single timed walk (5 m; 10 m at Navrongo); at or below the threshold (slowest 20%) = 1, else 0. | W2: 5/6 | F-FI |
|  | Grip strength | 2 | Handgrip strength, the Fried frailty phenotype "weakness" criterion. | Site- and sex-stratified 20th percentile of maximum grip strength (best of three dynamometer trials); at or below the threshold = 1 (weak), above = 0. | W2: 5/6 | F-FI |
|  | Insufficient physical activity | Both | Insufficient physical activity, based on continuous MET-minutes/week. | 1 if moderate-to-vigorous physical activity <600 MET-minutes/week; 0 otherwise. | W1: 6/6; W2: 5/6 | W1: F-FI, H-FI; W2: F-FI |
|  | Needs support to walk | 2 | Whether the participant needed physical support/assistance to complete the walk test. | Carried forward unchanged from the source data (already 0/1 at collection); 1 = needed support, 0 = did not. | W2: 5/6 | F-FI |
|  | Weight loss | 2 | Self-reported weight loss. | 1 if weight loss is reported; 0 if not; 'don't know' responses recoded to missing. | W2: 6/6 | F-FI, H-FI |
| **Cognition** | Delayed recall | 2 | Delayed recall of a 10-word list, an episodic memory measure. | Rescaled by ceiling of 10: deficit = 1 − (score/10), rounded to 2 dp. | W2: 3/6 | F-FI |
|  | Immediate recall | 2 | Immediate recall of a 10-word list, a short-term memory measure. | Rescaled by ceiling of 10: deficit = 1 − (score/10), rounded to 2 dp. | W2: 3/6 | F-FI |
|  | Orientation | 2 | Temporal and spatial orientation (MMSE-style orientation subtest). | Rescaled by ceiling of 8: deficit = 1 − (score/8), rounded to 2 dp. | W2: 3/6 | F-FI |
|  | Verbal fluency | 2 | Semantic/verbal fluency, number of animal names generated in 60 seconds. | Site-stratified (not sex-stratified) 20th percentile of animals named; at or below the threshold = 1, else 0. | W2: 3/6 | F-FI |
|  | Word-list recognition | 2 | Word-list recognition, a memory discrimination task. | Rescaled by ceiling of 20: deficit = 1 − (score/20), rounded to 2 dp. | W2: 3/6 | F-FI |
| **Sensory/Neurological** | Blindness | Both | Self-reported total blindness. | 1 = yes, 0 = no, based on self-report; 'don't know' responses recoded to missing. Source: self-report. | W1: 5/6; W2: 6/6 | W1: F-FI; W2: F-FI, H-FI |
|  | Expression loss | Both | Self-reported loss of expressive speech (neurological/stroke symptom). | 1 = yes, 0 = no, based on self-report; 'don't know' responses recoded to missing. Source: self-report. | W1: 5/6; W2: 5/6 | F-FI |
|  | Numbness | Both | Self-reported numbness (neurological symptom). | 1 = yes, 0 = no, based on self-report; 'don't know' responses recoded to missing. Source: self-report. | W1: 5/6; W2: 6/6 | W1: F-FI; W2: F-FI, H-FI |
|  | Understanding loss | Both | Self-reported loss of language comprehension (neurological/stroke symptom). | 1 = yes, 0 = no, based on self-report; 'don't know' responses recoded to missing. Source: self-report. | W1: 5/6; W2: 5/6 | F-FI |
|  | Vision loss | Both | Self-reported partial vision loss. | 1 = yes, 0 = no, based on self-report; 'don't know' responses recoded to missing. Source: self-report. | W1: 5/6; W2: 6/6 | W1: F-FI; W2: F-FI, H-FI |
|  | Weakness | Both | Self-reported one-sided body weakness (stroke symptom). | 1 = yes, 0 = no, based on self-report; 'don't know' responses recoded to missing. Source: self-report. | W1: 5/6; W2: 6/6 | W1: F-FI; W2: F-FI, H-FI |
| **Sleep** | Difficulty staying asleep | 2 | Self-reported difficulty staying asleep (sleep-maintenance insomnia symptom). | 5-point Likert mapped linearly to 0–1: 1 = 0, 2 = 0.25, 3 = 0.50, 4 = 0.75, 5 = 1.00. | W2: 6/6 | F-FI, H-FI |
|  | Sleep duration | 1 | Abnormal sleep duration (U-shaped risk relationship). | 1 if average sleep duration <6 hours/night (short sleep) OR >9 hours/night (long sleep); 0 if 6–9 hours/night (prespecified study range; adult recommendations [14]). | W1: 6/6 | F-FI, H-FI |
|  | Sleep interference | 2 | Self-reported degree to which sleep problems interfere with daytime functioning. | 5-point Likert mapped linearly to 0–1: 1 = 0, 2 = 0.25, 3 = 0.50, 4 = 0.75, 5 = 1.00. | W2: 6/6 | F-FI, H-FI |
|  | Sleeping difficulty | 2 | Self-reported general difficulty sleeping (sleep-onset / overall sleep quality). | 5-point Likert mapped linearly to 0–1: 1 = 0, 2 = 0.25, 3 = 0.50, 4 = 0.75, 5 = 1.00. | W2: 6/6 | F-FI, H-FI |
|  | Waking up tired | 2 | Self-reported frequency of waking up feeling tired/unrefreshed (non-restorative sleep). | 5-point Likert mapped linearly to 0–1: 1 = 0, 2 = 0.25, 3 = 0.50, 4 = 0.75, 5 = 1.00. | W2: 6/6 | F-FI, H-FI |
| **Respiratory** | Asthma | Both | Physician-diagnosed or treated asthma. | 1 if self-reported asthma diagnosis; 0 if not; NA otherwise. Treatment arms dropped because wave 1 collected no asthma treatment items. Source: self-reported physician diagnosis. | W1: 6/6; W2: 3/6 | W1: F-FI, H-FI; W2: F-FI |
|  | COPD | 2 | Self-reported chronic obstructive pulmonary disease or related chronic lung condition. | 1 if any COPD-subtype checkbox selected; 0 if the explicit “none” checkbox selected; NA if the explicit “don’t know” checkbox selected. | W2: 2/6 | F-FI |
|  | Respiratory (composite) | 2 | Any respiratory deficit across asthma, COPD and respiratory symptoms. | 1 if asthma, COPD or respiratory symptoms are present; 0 if all three are absent; NA otherwise. | W2: 3/6 | F-FI |
|  | Respiratory symptoms | 2 | Presence of any current respiratory symptom (wheeze, dyspnoea, sputum production, or chronic cough). | 1 if any of the five symptom items = yes; 0 if all available (non-missing) items = no with at least one valid answer; else NA. | W2: 0/6 | Excluded at every site: step 6 at three sites (r = 0.98 with the respiratory composite), steps 2 and 4 at the other three |
| **Infectious** | HIV status | Both | Confirmed HIV-positive status. | 1 if final HIV status = positive; 0 if negative; NA if missing/not tested. Source: laboratory-confirmed status. | W1: 3/6; W2: 4/6 | W1: F-FI*; W2: F-FI |
|  | Malaria | 1 | Self-reported history of malaria. | 1 = yes, 0 = no, based on self-report; 'don't know' responses recoded to missing. | W1: 3/6 | F-FI |
| **Cancer** | Cancer | Both | Self-reported history of any cancer diagnosis. | 1 if breast, cervical, prostate or other cancer is reported; 0 if all available responses are negative; NA otherwise. Source: self-reported diagnosis. | W1: 4/6; W2: 5/6 | F-FI |
| **Chronic Disease** | Kidney disease (self-reported) | Both | Self-reported (diagnosed) kidney disease. | 1 = yes, 0 = no, based on self-report; 'don't know' responses recoded to missing. Source: self-reported diagnosis. | W1: 4/6; W2: 5/6 | F-FI |
|  | Thyroid disease | Both | Self-reported diagnosed thyroid disorder. | 1 = yes, 0 = no, based on self-report; 'don't know' responses recoded to missing. Source: self-reported diagnosis. | W1: 5/6; W2: 3/6 | F-FI |
|  | Tuberculosis | 1 | Tuberculosis diagnosed in the past 12 months. | 1 = yes, 0 = no, based on self-report. | W1: 0/6 | Excluded at every site (steps 2 and 4) |
| **Musculoskeletal** | Joint pain or swelling | 2 | Self-reported joint swelling and/or pain (musculoskeletal symptom screen). | 1 if yes; 0 if no; NA if missing/declined/don't know. | W2: 6/6 | F-FI, H-FI |
|  | Pain | 1 | Self-reported chronic pain. | 1 = yes, 0 = no, based on self-report; 'don't know' responses recoded to missing. | W1: 5/6 | F-FI |
| **Trauma** | Lifetime trauma | 2 | Cumulative lifetime exposure to traumatic/adverse life events. | 1 if any of the 12 trauma items = yes; 0 if all available (non-missing) items = no with at least one valid answer; else NA. A summary any-exposure indicator, not a severity count. | W2: 2/6 | F-FI |

*F-FI, site-specific frailty index (built separately at each site from available variables); H-FI, harmonised frailty index (restricted to variables that passed screening at all six sites within a wave); ACR, albumin-to-creatinine ratio; BMI, body mass index; eGFR, estimated glomerular filtration rate; IMT, intima-media thickness; KDIGO, Kidney Disease: Improving Global Outcomes; MET, metabolic equivalent of task.*

**Appendix Table 2.** The ten-step procedure of Theou and colleagues [15]: published requirement, application in the AWI-Gen frailty indices and modifications. Steps were applied independently at each site and wave. The site-specific frailty index (F-FI) was calculated for each site and wave; the harmonised frailty index (H-FI) was then derived from variables common to all six sites within a wave.

| **Step** | **Step, as published** | **Requirement** | **As applied in AWI-Gen** | **Modification** |
| --- | --- | --- | --- | --- |
| **1** | Select every variable that measures a health problem | Exclude demographic, economic, social, environmental and health-behaviour variables. | Health-related variables only, each biologically or clinically plausible as a deficit. One health behaviour (insufficient physical activity) was retained as a marker of physical capacity. | Yes |
| **2** | Exclude variables with more than 5% missing values | ≤5% missing. | Retained where ≤10% missing at that site; a variable failing at one site was dropped there but kept at sites where it passed. At wave 1, two variables were retained above 10% missing (raised LDL cholesterol at Agincourt, HIV status at Nairobi), and at Soweto step 2 was assessed among men for 14 variables not collected from women. | Yes |
| **3** | Recode the responses to 0 (no deficit) through 1 (deficit) | Dichotomous 0/1; 3-level 0/0.5/1; 4-level 0/0.33/0.67/1; 5-level 0/0.25/0.5/0.75/1. | Same scheme. Dichotomous 0/1; ordinal variables spaced evenly. Graded clinical measures used published thresholds; performance and cognitive tests used AWI-Gen centiles stratified by site, and additionally by sex for grip strength and gait speed. | No |
| **4** | Exclude variables when coded deficits are too rare (<1%) or too common (>80%) | ≥1% and ≤80%. For non-dichotomous items the combined proportion with any deficit level > 0. | Retained where prevalence is ≥0.5% and ≤80% at that site. | Yes |
| **5** | Screen the coded variables for association with age | Plot mean deficit by age; exclude variables whose deficit does not increase with age. | Applied, with one class of exception: clinically established deficits (e.g. raised LDL cholesterol) were retained even where prevalence did not rise with age. No variable was excluded. | Yes |
| **6** | Screen the coded variables for correlation with each other | r > 0.95 excludes the member of the pair with more missing data. | Same rule; the more-missing variable of the flagged pair was removed at all six sites. No pair exceeded 0.95 at wave 1; one (respiratory symptoms and composite respiratory) exceeded it at wave 2. | No |
| **7** | Count the variables retained | At least 30 variables, covering multiple domains and several measurement types. | 25–37 variables per site at wave 1 and 32–48 at wave 2, spanning 9–11 domains at wave 1 and 8–13 at wave 2. Agincourt at wave 1 retained 25, the only site–wave below 30. | Yes, at one site–wave |
| **8** | Calculate the deficit index scores | Sum of deficits divided by the number of variables measured for that person. Do not score participants missing more than 20% of items. | Same. Denominators are individual-level, so a participant missing some items has a reduced denominator rather than being scored against the full set. At Soweto at wave 1, the 20% rule for women used the number of variables administered to women, because 14 variables were not collected from them. | Yes, at one site–wave |
| **9** | Test the characteristics of the deficit index | Positive association with age; right-skewed distribution; higher mean in women; 99th centile below 0.70. | All four tested at every site and wave. All four were met at 10 of 12 site–waves; at Nanoro, the mean score was not higher in women than in men at either wave. | No |
| **10** | Use the deficit index in analyses | Use as a continuous variable; report coding approaches and the reasons for any changes; publish syntax. | This paper documents construction and the step-9 characteristics. The screening and scoring syntax is published in Appendix Syntax. The index was also used as a continuous exposure to predict all-cause mortality (Appendix Table 6). | No |

*F-FI, site-specific frailty index; H-FI, harmonised frailty index.*

**Appendix Table 3.** Variable screening summary. Each cell shows the screening outcome for that variable at that site and wave. Sites are ordered West Africa (Nanoro, Navrongo), East Africa (Nairobi), South Africa (DIMAMO, Agincourt, Soweto).

|  |  | **Wave 1** | | | | | | **Wave 2** | | | | | |
| --- | --- | --- | --- | --- | --- | --- | --- | --- | --- | --- | --- | --- | --- |
| **Domain** | **Variable** | **Nan** | **Nav** | **Nai** | **DIM** | **Agi** | **Sow** | **Nan** | **Nav** | **Nai** | **DIM** | **Agi** | **Sow** |
| Cardiometabolic | CVD event | ✓ | ✓ | ✓ | ✓ | ✓ | ✓ | ✓ | ✓ | ✓ | ✓ | ✓ | ✓ |
|  | Carotid IMT, left | ✓ | ✓ | ✓ | ✓ | 2 | ✓ | 2 | 2 | ✓ | 2 | 2 | 2 |
|  | Carotid IMT, right | ✓ | ✓ | ✓ | ✓ | 2 | ✓ | 2 | 2 | ✓ | 2 | 2 | 2 |
|  | Diabetes | ✓ | ✓ | ✓ | ✓ | ✓ | ✓ | ✓ | ✓ | ✓ | ✓ | ✓ | ✓ |
|  | Diastolic blood pressure | ✓ | ✓ | ✓ | ✓ | ✓ | ✓ | ✓ | ✓ | ✓ | ✓ | ✓ | ✓ |
|  | Raised fasting glucose | ✓ | ✓ | ✓ | 2 | 2 | 2 | — | — | — | — | — | — |
|  | High cholesterol | — | — | — | — | — | — | ✓ | ✓ | ✓ | ✓ | ✓ | ✓ |
|  | Hypertension | ✓ | ✓ | ✓ | ✓ | ✓ | ✓ | ✓ | ✓ | ✓ | ✓ | ✓ | ✓ |
|  | Low HDL cholesterol | ✓ | ✓ | ✓ | ✓ | ✓ | ✓ | ✓ | ✓ | ✓ | ✓ | ✓ | ✓ |
|  | Non-HDL cholesterol | ✓ | ✓ | ✓ | ✓ | ✓ | ✓ | ✓ | ✓ | ✓ | ✓ | ✓ | ✓ |
|  | Pulse pressure | ✓ | ✓ | ✓ | ✓ | ✓ | ✓ | ✓ | ✓ | ✓ | ✓ | ✓ | ✓ |
|  | Raised LDL cholesterol | ✓ | ✓ | ✓ | ✓ | ✓ | 2 | ✓ | ✓ | ✓ | ✓ | ✓ | ✓ |
|  | Resting heart rate | ✓ | ✓ | ✓ | ✓ | ✓ | ✓ | ✓ | ✓ | ✓ | ✓ | ✓ | ✓ |
|  | Systolic blood pressure | ✓ | ✓ | ✓ | ✓ | ✓ | ✓ | ✓ | ✓ | ✓ | ✓ | ✓ | ✓ |
|  | Total cholesterol | ✓ | ✓ | ✓ | ✓ | ✓ | ✓ | — | — | — | — | — | — |
|  | Triglycerides | ✓ | ✓ | ✓ | ✓ | ✓ | ✓ | ✓ | ✓ | ✓ | ✓ | ✓ | ✓ |
| Renal | Albuminuria (ACR) | 2 | 2 | 2 | 2 | 2 | 2 | 2 | 2 | ✓ | 2 | ✓ | ✓ |
|  | Reduced eGFR and/or albuminuria | ✓ | ✓ | ✓ | ✓ | ✓ | ✓ | ✓ | ✓ | ✓ | ✓ | ✓ | ✓ |
|  | Raised urine protein concentration | ✓ | ✓ | ✓ | ✓ | 2 | ✓ | ✓ | ✓ | ✓ | ✓ | ✓ | ✓ |
|  | eGFR | ✓ | ✓ | ✓ | ✓ | ✓ | ✓ | ✓ | ✓ | ✓ | ✓ | ✓ | ✓ |
| Body Composition | Obesity | 2 | 2 | ✓ | ✓ | ✓ | ✓ | 2 | 2 | ✓ | 2 | ✓ | ✓ |
|  | Subcutaneous fat | ✓ | ✓ | ✓ | ✓ | 2 | ✓ | — | — | — | — | — | — |
|  | Underweight | ✓ | ✓ | ✓ | ✓ | ✓ | ✓ | ✓ | ✓ | ✓ | ✓ | ✓ | ✓ |
|  | Visceral fat | ✓ | ✓ | ✓ | ✓ | 2 | ✓ | 2 | 2 | ✓ | 2 | 2 | 2 |
|  | Waist–hip ratio | ✓ | ✓ | ✓ | ✓ | 2 | ✓ | ✓ | ✓ | ✓ | ✓ | ✓ | ✓ |
| Physical Frailty | Chair-stand time | — | — | — | — | — | — | ✓ | ✓ | — | ✓ | ✓ | ✓ |
|  | Gait speed | — | — | — | — | — | — | ✓ | ✓ | — | ✓ | ✓ | ✓ |
|  | Grip strength | — | — | — | — | — | — | ✓ | ✓ | — | ✓ | ✓ | ✓ |
|  | Insufficient physical activity | ✓ | ✓ | ✓ | ✓ | ✓ | ✓ | ✓ | 4c | ✓ | ✓ | ✓ | ✓ |
|  | Needs support to walk | — | — | — | — | — | — | ✓ | ✓ | — | ✓ | ✓ | ✓ |
|  | Weight loss | — | — | — | — | — | — | ✓ | ✓ | ✓ | ✓ | ✓ | ✓ |
| Cognition | Delayed recall | — | — | — | — | — | — | — | — | — | ✓ | ✓ | ✓ |
|  | Immediate recall | — | — | — | — | — | — | — | — | — | ✓ | ✓ | ✓ |
|  | Orientation | — | — | — | — | — | — | — | — | — | ✓ | ✓ | ✓ |
|  | Verbal fluency | — | — | — | — | — | — | — | — | — | ✓ | ✓ | ✓ |
|  | Word-list recognition | — | — | — | — | — | — | — | — | — | ✓ | ✓ | ✓ |
| Sensory/Neurological | Blindness | ✓ | ✓ | ✓ | ✓ | — | ✓ | ✓ | ✓ | ✓ | ✓ | ✓ | ✓ |
|  | Expression loss | ✓ | ✓ | ✓ | ✓ | — | ✓ | ✓ | 2 | ✓ | ✓ | ✓ | ✓ |
|  | Numbness | ✓ | ✓ | ✓ | ✓ | — | ✓ | ✓ | ✓ | ✓ | ✓ | ✓ | ✓ |
|  | Understanding loss | ✓ | ✓ | ✓ | ✓ | — | ✓ | ✓ | 2 | ✓ | ✓ | ✓ | ✓ |
|  | Vision loss | ✓ | ✓ | ✓ | ✓ | 2 | ✓ | ✓ | ✓ | ✓ | ✓ | ✓ | ✓ |
|  | Weakness | ✓ | ✓ | ✓ | ✓ | — | ✓ | ✓ | ✓ | ✓ | ✓ | ✓ | ✓ |
| Sleep | Sleeping difficulty | — | — | — | — | — | — | ✓ | ✓ | ✓ | ✓ | ✓ | ✓ |
|  | Difficulty staying asleep | — | — | — | — | — | — | ✓ | ✓ | ✓ | ✓ | ✓ | ✓ |
|  | Sleep duration | ✓ | ✓ | ✓ | ✓ | ✓ | ✓ | — | — | — | — | — | — |
|  | Sleep interference | — | — | — | — | — | — | ✓ | ✓ | ✓ | ✓ | ✓ | ✓ |
|  | Waking up tired | — | — | — | — | — | — | ✓ | ✓ | ✓ | ✓ | ✓ | ✓ |
| Respiratory | Asthma | ✓ | ✓ | ✓ | ✓ | ✓ | ✓ | ✓ | 2 | ✓ | 2 | ✓ | 2 |
|  | COPD | — | — | — | — | — | — | ✓ | 2 | 2 | 2 | ✓ | 2 |
|  | Respiratory (composite) | — | — | — | — | — | — | ✓ | 2 | ✓ | 2 | ✓ | 2 |
|  | Respiratory symptoms | — | — | — | — | — | — | 6 | 2 | 6 | 2 | 6 | 2 |
| Infectious | HIV status | — | — | ✓ | ✓ | ✓ | 2 | — | — | ✓ | ✓ | ✓ | ✓ |
|  | Malaria | 4c | 4c | 4c | ✓ | ✓ | ✓ | — | — | — | — | — | — |
| Cancer | Cancer | 2 | ✓ | ✓ | ✓ | ✓ | 2 | ✓ | 2 | ✓ | ✓ | ✓ | ✓ |
| Chronic Disease | Kidney disease (self-reported) | 2 | 2 | ✓ | ✓ | ✓ | ✓ | ✓ | 2 | ✓ | ✓ | ✓ | ✓ |
|  | Thyroid disease | ✓ | ✓ | ✓ | — | ✓ | ✓ | ✓ | 2 | 2 | ✓ | 2 | ✓ |
|  | Tuberculosis | 2 | 2 | 2 | 2 | 2 | 2 | — | — | — | — | — | — |
| Musculoskeletal | Joint pain or swelling | — | — | — | — | — | — | ✓ | ✓ | ✓ | ✓ | ✓ | ✓ |
|  | Pain | ✓ | ✓ | ✓ | ✓ | ✓ | — | — | — | — | — | — | — |
| Trauma | Lifetime trauma | — | — | — | — | — | — | — | ✓ | 4c | 4c | ✓ | 4c |
|  | Variables retained | 33 | 34 | 37 | 36 | 25 | 33 | 40 | 32 | 40 | 43 | 48 | 45 |

*Codes: check mark = retained in the site-specific frailty index (F-FI); 2 = excluded for missing data (step 2) or rarity (step 4); 4c = excluded as too common (over 80% prevalence); 6 = excluded for high correlation with another variable (r > 0.95); dash = variable not collected at that site and wave. F-FI, site-specific frailty index. Nan, Nanoro; Nav, Navrongo; Nai, Nairobi; DIM, DIMAMO; Agi, Agincourt; Sow, Soweto. Step numbers refer to the ten-step procedure of Theou and colleagues (Appendix Table 2). Two variables were retained by exception above the 10% missing-data threshold: raised LDL cholesterol at Agincourt (11.3% missing, wave 1) and HIV status at Nairobi (11.2% missing, wave 1). Self-reported malaria exceeded 90% prevalence at three West and East African sites at wave 1. Lifetime trauma exposure exceeded 80% at three sites at wave 2 and was not collected at Nanoro. Insufficient physical activity exceeded 80% at Navrongo at wave 2. Tuberculosis was excluded at every site at wave 1 for missing data or rarity (steps 2 and 4) and was not assessed at wave 2. Respiratory symptoms were excluded at all six wave 2 sites: at Agincourt, Nairobi and Nanoro for redundancy with the respiratory composite (step 6: r = 0.98), and at the other three sites for missing data or rarity (steps 2 and 4).*

**Appendix Table 4.** Sensitivity analyses (wave 1 only). Panel A compares the site-specific index with a combined-measures index, a sensitivity analysis distinct from the harmonised index, in which closely related variables (for example, hypertension and raised systolic and diastolic blood pressure, three deficits derived from the same blood pressure measurement) were averaged into a single item. Panel B compares the harmonised index with and without insufficient physical activity.

|  | **Index** | **Variables** | **Mean** | **99th centile** | **Site rank (Spearman)** |
| --- | --- | --- | --- | --- | --- |
| **A** | Site-specific (F-FI) | 25–37 | 0.182 | 0.500 | — |
|  | Combined-measures index | 18–21 | 0.153 | 0.425 | 1.00 |
| **B** | Harmonised (H-FI) | 17 | 0.212 | — | — |
|  | H-FI without physical activity | 16 | 0.202 | — | 0.94 |

*F-FI, site-specific frailty index; H-FI, harmonised frailty index. Site rank compares the ranking of the six sites by mean score between the two indices in each panel. Panel A uses site-specific index scores; Panel B uses harmonised index scores. Panel A includes the 11,700 wave 1 participants with both scores; variable counts are per site. Combined-measures index: nine groups of related variables were each averaged into one item: blood pressure (hypertension, raised systolic and diastolic blood pressure); lipids (low HDL, raised LDL, non-HDL and total cholesterol, raised triglycerides); glycaemia (diabetes, raised fasting glucose); carotid intima-media thickness (left, right); renal (reduced eGFR and/or albuminuria, albumin-to-creatinine ratio, eGFR, urine protein); central adiposity (obesity, waist-to-hip ratio, visceral fat, subcutaneous fat); vision (vision loss, blindness); communication (expression loss, understanding loss); and neuromuscular (weakness, numbness). All other variables were kept as single items. Only variables that passed screening at the participant's site were used; the score is the mean of the participant's items, and participants missing more than 20% of their site's items were not scored.*

**Appendix Table 5.** Harmonised frailty index (H-FI) summary by site and wave. The H-FI includes only variables that passed screening at all six sites within a wave (17 at wave 1, 27 at wave 2). **The four step 9 criteria of Theou and colleagues are also shown for the H-FI.**

| **Wave** | **Country** | **Site** | **N scored** | **Items** | **H-FI, mean (SD)** | **ρ age** | **Skewness** | **99th centile** | **Step 9** |
| --- | --- | --- | --- | --- | --- | --- | --- | --- | --- |
| 1 | Burkina Faso | Nanoro | 2,072 | 17 | 0.145 (0.100) | 0.122 | 1.05 | 0.471 | 3/4 |
| 1 | Ghana | Navrongo | 2,010 | 17 | 0.160 (0.109) | 0.162 | 0.76 | 0.471 | 4/4 |
| 1 | Kenya | Nairobi | 1,999 | 17 | 0.193 (0.120) | 0.235 | 0.74 | 0.529 | 4/4 |
| 1 | South Africa | DIMAMO | 1,388 | 17 | 0.239 (0.128) | 0.323 | 0.45 | 0.544 | 4/4 |
| 1 | South Africa | Agincourt | 2,271 | 17 | 0.270 (0.133) | 0.259 | 0.16 | 0.588 | 4/4 |
| 1 | South Africa | Soweto | 1,931 | 17 | 0.275 (0.133) | 0.232 | 0.33 | 0.602 | 4/4 |
| 2 | Burkina Faso | Nanoro | 1,485 | 27 | 0.176 (0.090) | 0.141 | 0.89 | 0.443 | 3/4 |
| 2 | Ghana | Navrongo | 1,175 | 27 | 0.128 (0.082) | 0.179 | 0.93 | 0.366 | 4/4 |
| 2 | Kenya | Nairobi | 1,182 | 27 | 0.254 (0.119) | 0.219 | 0.40 | 0.565 | 4/4 |
| 2 | South Africa | DIMAMO | 1,161 | 27 | 0.218 (0.108) | 0.274 | 0.52 | 0.504 | 4/4 |
| 2 | South Africa | Agincourt | 1,249 | 27 | 0.255 (0.112) | 0.298 | 0.22 | 0.528 | 4/4 |
| 2 | South Africa | Soweto | 1,405 | 27 | 0.249 (0.113) | 0.218 | 0.46 | 0.546 | 4/4 |

*H-FI, harmonised frailty index (restricted to variables that passed screening at all six sites within a wave). Sites are ordered West Africa, East Africa, South Africa within each wave. ρ age, Spearman rank correlation with age. Step 9 criteria: (i) positive age association, (ii) right-skewed distribution, (iii) higher mean in women than men, (iv) 99th centile below 0.70. At Nanoro, the mean score was not higher in women than in men at either wave.*

**Appendix Table 6.** Association between the wave 1 site-specific (F-FI) and harmonised (H-FI) frailty indices and all-cause mortality. Cox proportional hazards models used attained age as the timescale, with left truncation at age of entry, stratified by site and adjusted for sex. Site-specific models are fitted separately. The hazard ratio expresses the relative increase in mortality hazard per 0.1-unit increase in the frailty index.

|  | **N** | **Deaths** | **HR per 0.1 FI** | **95% CI** |
| --- | --- | --- | --- | --- |
| Pooled (all sites) | 9,575 | 640 | 1.32 | 1.21–1.43 |
| Pooled, harmonised index (H-FI) | 9,536 | 633 | 1.27 | 1.19–1.35 |
| Nanoro | 1,634 | 64 | 1.80 | 1.35–2.40 |
| Navrongo | 1,962 | 170 | 1.81 | 1.52–2.15 |
| Nairobi | 1,645 | 103 | 1.15 | 0.91–1.46 |
| DIMAMO | 764 | 56 | 1.40 | 1.06–1.85 |
| Agincourt | 1,988 | 138 | 1.11 | 0.94–1.31 |
| Soweto | 1,582 | 109 | 1.25 | 1.05–1.50 |

*HR, hazard ratio; CI, confidence interval; FI, frailty index; F-FI, site-specific frailty index; H-FI, harmonised frailty index. Sites are ordered West Africa, East Africa, South Africa. Harrell C-statistic for the pooled model: 0.62 (site-specific index) and 0.63 (harmonised index). The harmonised model excludes 39 participants (7 deaths) with more than 20% of harmonised items missing.*
