## Appendix Syntax for "Applying a standardised frailty index construction framework across six African research sites in the AWI-Gen study"

### 1. Appendix Syntax

Step 10 of the procedure of Theou and colleagues asks that coding approaches, reasons for exclusion and any change from the standard procedure be reported, and that syntax be published as a supplement. The syntax below states every threshold and decision rule applied, in the order of the ten steps. It is written for readability rather than to be run as it stands; the complete pipeline, which reproduces every table and figure in the paper from the raw data files, is deposited separately.

All code is R. Screening is applied within each site and each wave, so every rule below is evaluated on the participants at one site at one wave.

#### 1.1. Constants

```
# Survey missing-value sentinels, recoded to NA before any screening
MISSING_CODES        <- c(-999, -555, -8, -111, -222, 401)

# Step 2. Maximum missing data for a variable, within a site.
# The procedure specifies 5 and permits a higher value where too few
# variables would otherwise be retained. We used 10.
MISS_THRESHOLD       <- 10    # per cent

# Step 4. Prevalence bounds, within a site. The procedure specifies a
# lower bound of 1. We used 0.5. The upper bound is unchanged.
PREV_MIN             <- 0.5   # per cent with any deficit
PREV_MAX             <- 80    # per cent at the maximum deficit score

# Step 6. Correlation above which the more-missing variable is removed.
CORR_THRESHOLD       <- 0.95

# Step 7. Minimum variables required.
MIN_VARIABLES        <- 30

# Step 8. Maximum proportion of a participant’s variables that may be
# missing before no score is calculated.
MISS_ITEMS_THRESHOLD <- 0.20
```

#### 1.2. Step 1. Select every variable that measures a health problem

```
# Health variables only. Demographic, socioeconomic, educational and
# household variables are excluded and used only as covariates elsewhere.
# One health-behaviour variable, insufficient physical activity, was
# retained; the procedure excludes behaviours. See Appendix Table 2.
candidates <- health_variables(wave)   # 40 at wave 1, 53 at wave 2
```

#### 1.3. Steps 2 and 4. Screening within each site

```
for (site in sites) for (v in candidates) {

  x        <- recode_missing(data[[v]][data$site == site], MISSING_CODES)
  miss_pct <- 100 * mean(is.na(x))

  # Prevalence is evaluated on non-missing responses. For variables with
  # more than two levels the lower bound applies to the proportion with
  # any deficit and the upper bound to the proportion at the maximum,
  # as the procedure specifies.
  prev_any  <- 100 * mean(x >  0, na.rm = TRUE)
  prev_full <- 100 * mean(x == 1, na.rm = TRUE)

  step2 <- miss_pct <= MISS_THRESHOLD || is_exception(site, v)
  step4 <- prev_any >= PREV_MIN && prev_full <= PREV_MAX

  # A variable failing either screen is excluded at this site only,
  # not across the cohort.
  retained[site, v] <- step2 && step4
}
```

**Exceptions to step 2 were granted only with a recorded reason. At wave 1, two variables were retained above 10% missing, and at Soweto step 2 was assessed among men for 14 variables not collected from women. Wave 2 required none (Appendix Table 2).**

```
EXCEPTIONS <- list(
  list(site = "Agincourt", var = "LDL",
       reason = "11.3% missing, arising from the fasting protocol shared
                 with glucose; retained at all other sites"),
  list(site = "Nairobi",   var = "HIV",
       reason = "11.2% missing, arising from indeterminate laboratory
                 results rather than non-collection")
)

# At Soweto, several biospecimen and questionnaire modules were not
# administered to women. For 14 variables identified as having more than
# 40% missing data overall at Soweto but under 10% among men, step 2 was
# evaluated among men only. Structural non-collection in one sex is not a
# data-quality failure for the sex in whom the variable was measured.
SOWETO_MALE_ONLY_STEP2 <- TRUE
```

#### 1.4. Step 3. Recode the responses to 0 through 1

```
# Dichotomous
hypertension <- ifelse(sbp >= 140 | dbp >= 90 | on_treatment, 1, 0)

# Three levels, equally spaced
acr <- dplyr::case_when(acr_mg_mmol <   3 ~ 0,
                        acr_mg_mmol <= 30 ~ 0.5,
                        acr_mg_mmol >  30 ~ 1)

# Five levels, equally spaced, following KDIGO stages
egfr <- dplyr::case_when(egfr_ml_min >= 90 ~ 0,
                         egfr_ml_min >= 60 ~ 0.25,
                         egfr_ml_min >= 45 ~ 0.5,
                         egfr_ml_min >= 30 ~ 0.75,
                         egfr_ml_min <  30 ~ 1)

# Participants who are underweight are coded missing on obesity rather
# than 0, undernutrition being represented by a separate variable.
obesity <- dplyr::case_when(bmi <  18.5 ~ NA_real_,
                            bmi <  25   ~ 0,
                            bmi <  30   ~ 0.5,
                            bmi >= 30   ~ 1)
```

#### 1.5. Step 5. Screen the coded variables for association with age

```
rho <- cor(deficit, age, method = "spearman", use = "complete.obs")
trend <- classify_trend(deficit, age)   # increasing / plateau / flat / decreasing

# The procedure excludes variables whose deficit does not increase with
# age. Variables that were flat or decreasing but are established clinical
# deficits were retained. Across sites, 29 checks at wave 1 and 38 at
# wave 2 were flagged; all were retained, so this screen excluded
# nothing. See Appendix Table 2.
retain_step5 <- trend %in% c("increasing", "plateau") |
                established_clinical_deficit(v)
```

#### 1.6. Step 6. Screen the coded variables for correlation with each other

```
for (site in sites) {
  R <- cor(retained_matrix[site], method = "spearman", use = "pairwise")
  flagged <- which(abs(R) > CORR_THRESHOLD & upper.tri(R), arr.ind = TRUE)
  # The more-missing member of a flagged pair is removed from the index at
  # every site, so that the variable set cannot differ between sites
  # for a reason unrelated to data availability.
  drop_cohort_wide <- more_missing_of(flagged)
}
```

#### 1.7. Step 8. Calculate the frailty index scores

```
# The index is the sum of a participant’s deficit scores divided by the
# number of variables measured for that participant, so the denominator
# is individual.
fi <- rowSums(items, na.rm = TRUE) / rowSums(!is.na(items))

# No score is calculated where more than 20% of the participant’s own
# variables are missing.
n_expected <- ncol(items)
too_sparse <- rowSums(is.na(items)) > floor(n_expected * MISS_ITEMS_THRESHOLD)
fi[too_sparse] <- NA

# Soweto, wave 1, requires a sex-specific denominator for this rule only.
# Women there were not administered 14 of the 33 variables, which
# exceeds the 6 permitted, so applying the rule on the full variable set
# would have left every woman at that site unscored. The denominator
# for the rule is therefore the number of variables administered to that
# participant’s sex. The index itself is unchanged, since it already
# divides by the variables each participant actually has.
n_expected_soweto_women <- length(variables_administered_to_women)

# Applied at wave 1 this left 327 of 12,032 participants unscored, and at
# wave 2, 101 of 7,807.
```

#### 1.8. Harmonised index

```
# Variables retained at every site within a wave form the harmonised
# index: 17 at wave 1 and 27 at wave 2. It is scored with the step 8
# rules above, including the 20% rule.
harmonised_vars <- colnames(retained)[colSums(retained) == length(sites)]
fi_harm <- rowSums(items[, harmonised_vars], na.rm = TRUE) /
           rowSums(!is.na(items[, harmonised_vars]))
```

#### 1.9. Step 9. Test the characteristics of the frailty index

```
for (site in sites) for (w in waves) {
  c1 <- cor(fi, age, method = "spearman") > 0        # rises with age
  c2 <- moments::skewness(fi) > 0                    # right-skewed
  c3 <- mean(fi[sex == "Female"]) > mean(fi[sex == "Male"])
  c4 <- quantile(fi, 0.99) < 0.70                    # submaximal limit
}

# All four were met at 10 of 12 site-waves. The exception was the third
# criterion at Nanoro, at both waves. The procedure notes that an index
# built predominantly from physical signs and laboratory measurements may
# show a reduced, absent or reversed sex difference, and that a sample
# with a limited age range may show little correlation with age.
```

#### 1.10. Step 10. Use the frailty index in analyses

```
# The wave 1 index is used to predict all-cause mortality. Deaths were
# identified when participants were traced for wave 2 and dated to the
# midpoint between the participant’s wave 1 assessment and the start of
# wave 2 at their site. All deaths are counted whatever the cause (cause is
# recorded for only 4 of 666 deaths); untraced participants are excluded.
library(survival)
fit <- coxph(Surv(age_entry, age_exit, died) ~ I(fi / 0.1) + sex + strata(site),
             data = wave1_followup)

# Attained age is the timescale, with left truncation at age at wave 1.
# The model is repeated with the harmonised index and within each site;
# discrimination is summarised with the Harrell C-statistic.
summary(fit)$concordance
```
